# Viral hepatitis status and clinical characteristics of patients with hepatocellular carcinoma in Tanzania: A five-year review from 2020-2024

**DOI:** 10.64898/2026.12.22.26371216

**Authors:** Salim S. Masoud, Raidah R. Gangji, Anjela Charles, Mark Lugwisha, Zacharia L. Laizer, Upendo Kibwana, Lilian Nkinda, Dominic Renatus, Edesio H. Makaria, Makubi Majura, Mabula Kasubi, Mtebe Majigo, Agricola Joachim, Joel Manyahi, Doreen Kamori

## Abstract

Hepatocellular carcinoma (HCC) is a leading cause of cancer-related death in sub-Saharan Africa, and chronic hepatitis B virus (HBV) infection is a major risk factor. Data describing the clinical and viral profile of patients with HCC in Tanzania are limited. This study describes the demographic, clinical, and HBV/HCV status profile of patients with HCC recorded at Muhimbili National Hospital (MNH), Dar es Salaam, from 2020 to 2024.A retrospective cross-sectional study used secondary data from patients with HCC admitted at MNH between January 2020 and December 2024. Records with incomplete data were excluded. Age, sex, jaundice, cirrhosis, alcohol use, and HIV, HBV and HCV status were extracted from hospital records, cancer registries and electronic health records. Categorical variables were summarized as frequencies and percentages, and continuous variables as medians with interquartile ranges (IQR). HBV-only, HBV-and-HCV, and neither group were compared using Kruskal-Wallis, chi-square or Fisher’s exact tests, significance was set at p < 0.05. Of 197 patients, 119 (60.4%) had HBV only, 9 (4.6%) HBV and HCV, 1 (0.5%) HCV only, and 68 (34.5%) neither virus. Median age was 42 years (IQR 35–55) and 71% were male. Age (p=0.0024), sex (p=0.017) and alcohol use (p<0.001) differed by group: HBV-only patients were youngest (39 years), and alcohol use was reported by 18% of the HBV-only group versus 44% of the neither group. Cirrhosis, jaundice and HIV were documented in 24%, 44% and 5%. Cases peaked in 2021 (63; 32%). HBV passivity was common among patients with HCC at MNH, particularly among younger patients. Approximately one-third of patients had neither HBV nor HCV detected, and reported alcohol use was more frequent in this group. These findings highlight the importance of strengthening HBV prevention, screening, and linkage of care, while supporting further research into the potential contributions of other HCC risk factors in Tanzania.

## Introduction

Hepatocellular carcinoma (HCC) is the most common type of liver cancer involving the liver cells, hepatocytes, the diagnosis relay on blood test, imaging test and liver biopsy. HCC occurs mainly in people with chronic infection of either Hepatitis B virus or Hepatitis C virus, heavy alcohol consumption, exposure to aflatoxins, and who have accumulation of fat in liver. Hepatocellular carcinoma can be diagnosed through blood test, imaging test and liver biopsy (1-3). Chronic hepatitis B is a significant risk factor for HCC due to liver cell necrosis, inflammation, cytokine production, and fibrosis. Continuous hepatocyte necrosis and rapid regeneration during chronic HBV infection can lead to mutations and the selection of malignant cells(4). Research have reported significant higher levels of HBsAg and anti-HBc in blood of HCC patients compared to controls (5, 6), the development of carcinogenic cells is due to the immune response of the liver cell after the integration with HBV circular DNA inducing hepatic inflammation (7).

Furthermore, the prognosis, pathogenicity of the liver disease and response to the antiviral therapy differs among patients. Understanding the relationship between HBV and HCC will improve necessary intervention of controlling the trends of HCC through preventing the community from HBV infections and assessing the necessary therapy for the virus and carcinogens (8,9). Tanzania launched a national strategic plan for viral hepatitis control in 2018, with interventions including infant HBV vaccination, screening, antiviral treatment, and vaccination of high-risk groups such as pregnant women and healthcare workers, although uptake in these groups remains low (10, 11).

Although there has been significant advancement in managing HBV and HCC, a crucial research gap exists in fully understanding the HBV burden among HCC patients in Tanzania. Previous Tanzanian studies have described the clinical characteristics and hepatitis status of patients with HCC. This lack of comprehensive view of the epidemiology of HBV among patients with HCC hinders the target interventions and policies to standardize care practices. This study aimed to assess the prevalence of HBV among patients diagnosed with hepatocellular carcinoma (HCC) at MNH. This assessment will provide a thorough understanding of HBV burden in HCC patient.

## Methods

### Study design, duration, and area

A cross sectional study was conducted at Muhimbili National Hospital (MNH), Dar es Salaam, Tanzania using secondary data in 02/06/2025 to 26/06/2025 from patients with HCC admitted at MNH from 01/01/2020 to 31/12/2024. MNH is a 1,500-bed national referral and teaching hospital serving as the primary tertiary center for the country. It has specialized divisions dealing with liver cases including gastroenterology department, the liver cancer cases and HBV clinic.

### Study population

The study involved all patients with HCC admitted at MNH from 2020-2024 and were tested for HBV/ and HCV and other viruses in the specific period and place. The study excluded patients with incomplete medical records. HCC was a confirmatory diagnosis through histopathology.

### Sample size estimation

A total of 197 records were included in the study. The sample size was estimated using the single-population proportion formula (N=Z^2^P(1−P)/E^2^), assuming an HBV prevalence of 66.2% among HCC patients in Tanzania (12), a 95% confidence level (Z=1.96) and a 5% margin of error (E=0.05). This gave a required sample size of 344. Because this was a retrospective record review, all eligible HCC records within the study period were included (n=197), which is below the calculated size. The achieved margin of error was approximately 6.6%.

### Data collection

Demographic data (age and sex), clinical information (jaundice, cirrhosis, alcohol consumption) and laboratory finding (HBV, HCV, HIV status ) were collected from from hospital records, cancer registries, and electronic health records at the gastroenterology department of MNH and being filled in data collection sheet.

### Data analysis

Data were summarised using frequencies and percentages for categorical variables and medians with interquartile ranges (IQR) for continuous variables. Characteristics were compared across three viral-status groups (HBV only, HBV and HCV, neither) using the Kruskal-Wallis test for age and the chi-square or Fisher’s exact test for categorical variables.

The single HCV-only case was excluded from group comparisons. Annual case counts were described by year and viral status. Significance was set at p < 0.05.

### Ethical consideration

The study receive ethical approval from Muhimbili University of Health and Allied Sciences Institutional Review Bord with Reference number DA.282/298/02L/691, the need for consent was waived by the ethics committee. The permission to access patient’s information was obtained MNH management. All collected data were anonymized using unique identification numbers to maintain patient confidentiality.

## Results

### Study population and viral-status distribution

A total of 197 unique records of patients with HCC were included in the study. Of these, 119 (60.4%) were HBV-positive, one (0.5%) was HCV-only positive, nine (4.6%) were positive for both HBV and HCV, and 68 (34.5%) were negative for both. The overall median age was 42 years (IQR: 35-55) and differed significantly across the groups (p=0.0024), with the highest median age among patients with neither infection. Male made up 71% (139) of the sample, and sex distribution differed by viral-status group (p=0.017). Alcohol use also differed significantly across the groups (p<0.001), being reported by 21 patients (18%) in the HBV-only group, 4 (44%) in the coinfected group, and 30 (44%) in the group with neither infection.The largest number of cases was recorded in 2021 (62; 32%), but the annual distribution did not differ significantly by viral-status group (p=0.438). Differences in jaundice, HIV status, and cirrhosis were not statistically significant (p=0.095, p=0.054, and p=0.266, respectively) (Table 1).

**Table 1.** Socio-demographic and clinical characteristics of HCC cases by viral status (n=196). Values were presented as median (IQR) or n(%); p-values compared the HBV-only, HBV-and-HCV, and neither groups. The HCV-only case was excluded from this three-group comparison.

| **Characteristic** | **Overall (N=196)** | **HBV only (n=119)** | **Both (n=9)** | **Neither (n=68)** | **p-value** |
|---|---|---|---|---|---|
| **Age, median (IQR)** | 42 (35–55) | 39 (33–48) | 45 (41–71) | 48 (36–63) | 0.0024 |
| **Sex, n(%)** |  |  |  |  |  |
| Female | 57 (29) | 28 (24) | 1 (11) | 28 (41) | 0.017 |
| Male | 139 (71) | 91 (76) | 8 (89) | 40 (59) |  |
| **Year of record, n(%)** |  |  |  |  |  |
| 2020 | 38 (19) | 23 (19) | 2 (22) | 13 (19) | 0.438 |
| 2021 | 62 (32) | 34 (29) | 2 (22) | 26 (38) |  |
| 2022 | 39 (20) | 27 (23) | 2 (22) | 10 (15) |  |
| 2023 | 25 (13) | 13 (11) | 3 (33) | 9 (13) |  |
| 2024 | 32 (16) | 22 (19) | 0 (0) | 10 (15) |  |
| **Jaundice, n(%)** |  |  |  |  |  |
| No | 109 (56) | 62 (52) | 3 (33) | 44 (65) | 0.095 |
| Yes | 87 (44) | 57 (48) | 6 (67) | 24 (35) |  |
| **Alcohol use, n(%)** |  |  |  |  |  |
| No | 141 (72) | 98 (82) | 5 (56) | 38 (56) | <0.001 |
| Yes | 55 (28) | 21 (18) | 4 (44) | 30 (44) |  |
| **HIV status, n(%)** |  |  |  |  |  |
| No | 186 (95) | 115 (97) | 7 (78) | 64 (94) | 0.054 |
| Yes | 10 (5) | 4 (3) | 2 (22) | 4 (6) |  |
| **Cirrhosis, n(%)** |  |  |  |  |  |
| No | 148 (76) | 85 (71) | 8 (89) | 55 (81) | 0.266 |
| Yes | 48 (24) | 34 (29) | 1 (11) | 13 (19) |  |

HCV case was excluded, making n=196

### Number of HCC cases from 2020 to 2024

A total of 197 HCC cases were recorded between 2020 and 2024, with the annual count varying over the study period. Cases increased from 38 (19%) in 2020 to a peak of 63 (32%) in 2021, then declined to 39 (20%) in 2022 and 25 (13%) in 2023. In 2024, the number rose slightly to 32 (16%) cases, showing a modest increase after the lowest count in 2023 (Figure 2).

**Figure 1.**
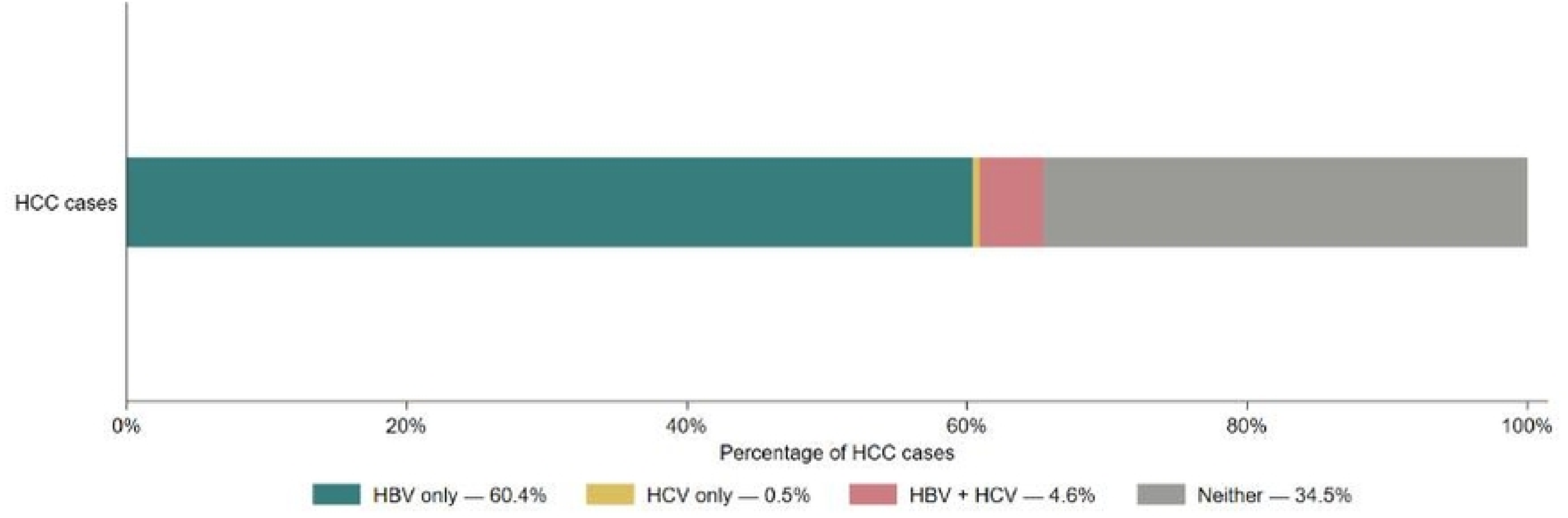
Distribution of HCC cases by HBV and HCV status (N=197). The 100% stacked bar shows the percentage of cases in each mutually exclusive category: HBV only, HCV only, HBV and HCV, or neither.

**Figure 2.**
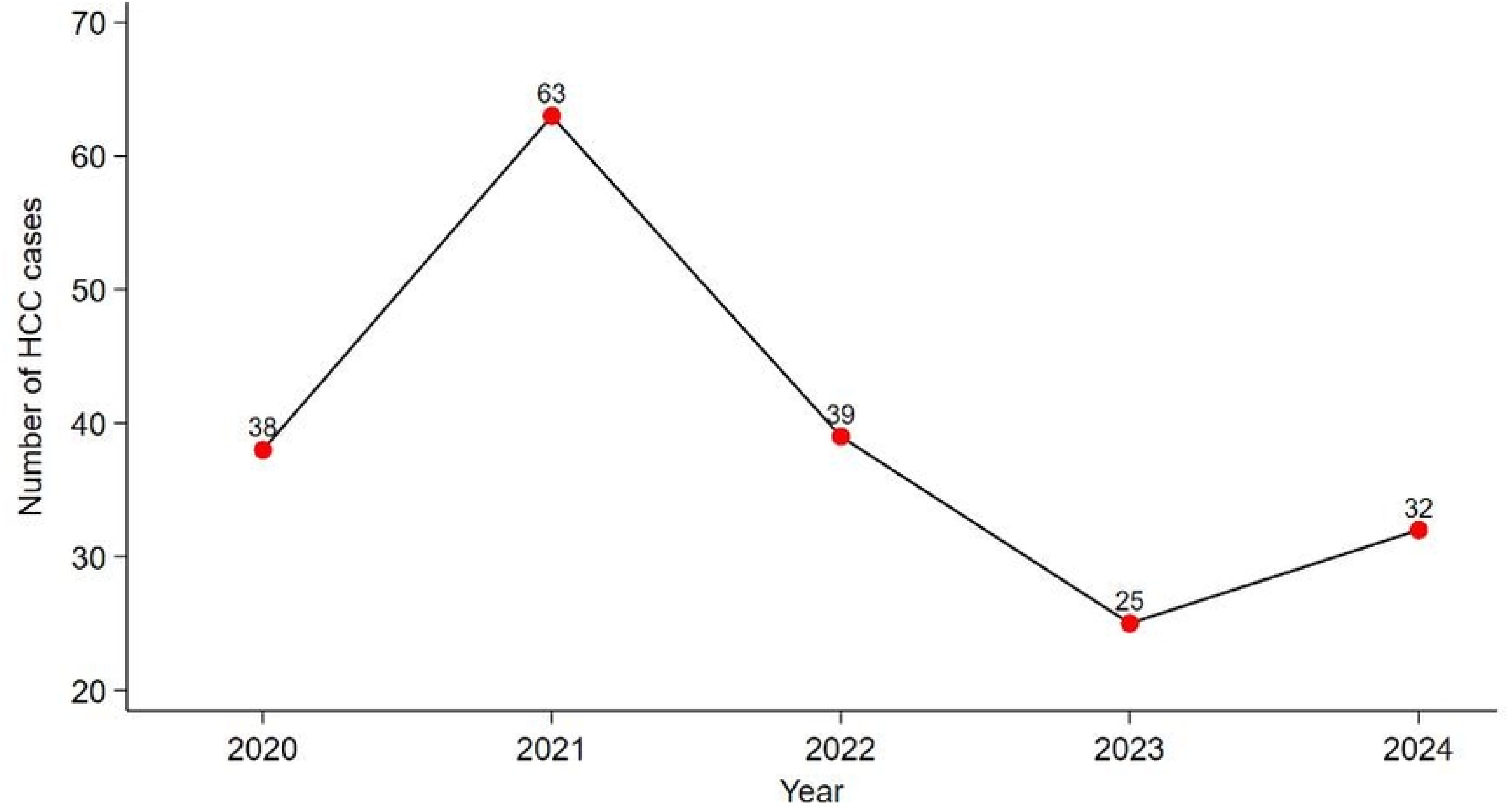
Number of HCC cases recorded by year, 2020-2024. Points show the annual case counts; showing the trend over time.

### Annual number of HCC cases by viral status from 2020 to 2024

HBV-only cases were the most numerous in each year, rising from 23 in 2020 to 34 in 2021, increased to 27 in 2022,declining to 13 in 2023, and increasing to 22 in 2024. Cases in the neither group numbered 13 in 2020, peaked at 26 in 2021, and then remained between 9 and 10 annually, while HBV-and-HCV coinfection was uncommon, with 0–3 cases per year. The yearly distribution did not differ significantly across the three viral-status groups (p=0.438) (Figure 3).

**Figure 3.**
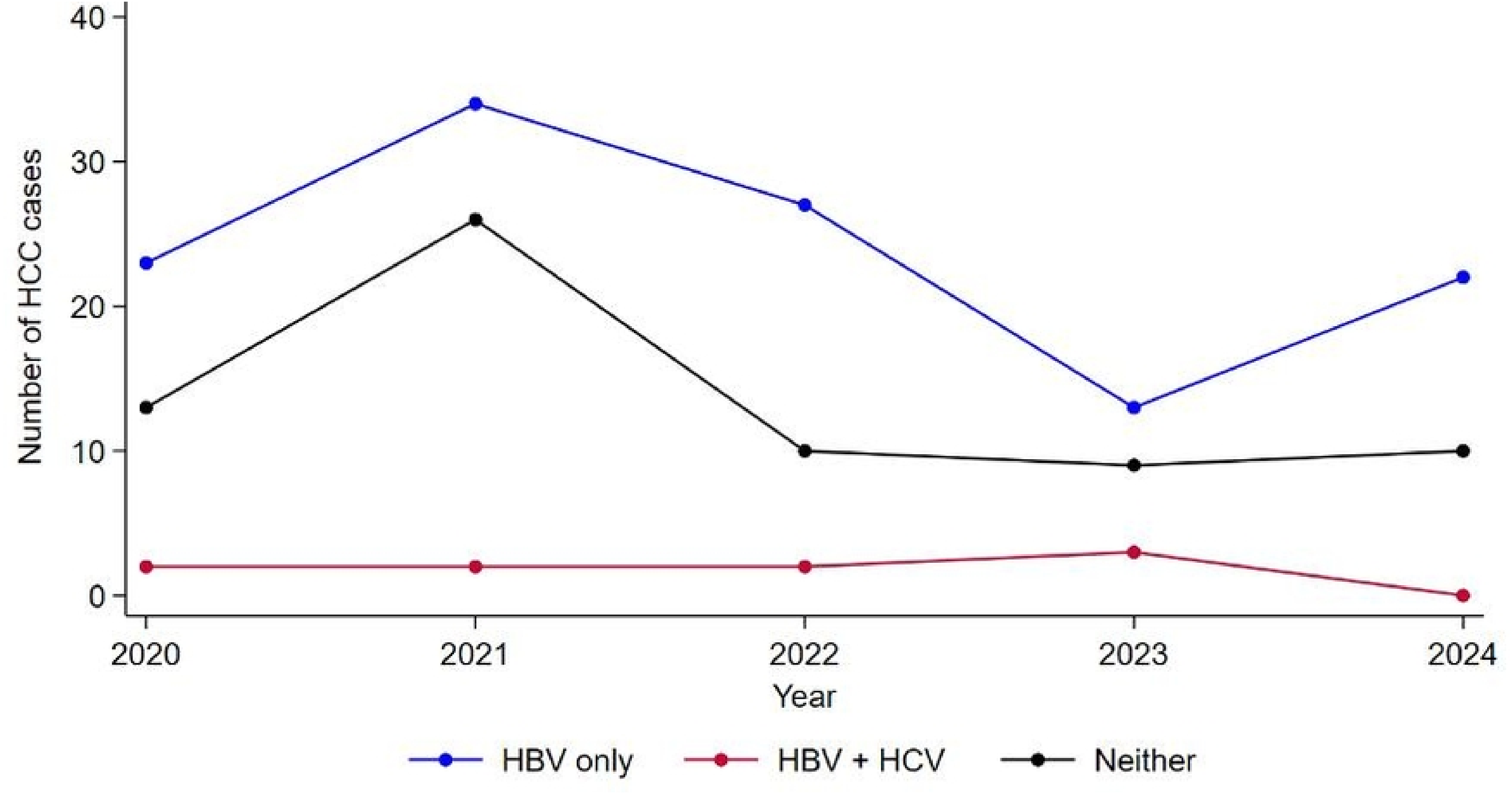
Annual number of HCC cases by viral status, 2020–2024 (N=196). The figure compares HBV-only, HBV-and-HCV, and neither groups; the single HCV-only case is excluded.

## Discussion

This study provides data on the viral epidemiology of HCC at the national referral hospital in Tanzania, demonstrating that HBV remains the dominant aetiological factor, accounting for 60.4% of cases. This finding aligns with the established literature from sub-Saharan Africa, where HBV contributes to 55-70% of HCC cases (5,6). The 4.6% HBV/HCV co-infection rate is notably lower than reported in some West African cohorts but consistent with Tanzanian data suggesting HCV plays a lesser role in hepatocarcinogenesis in this region (13). However, 34.5% of cases were negative for both HBV and HCV. In high-income settings, such ‘non-B non-C’ HCC is increasingly attributed to Metabolic Dysfunction-Associated Steatotic Liver Disease (MASLD) and alcohol-related liver disease (3,14). In Tanzania, where aflatoxin B1 exposure (2) remains widespread and alcohol consumption patterns are poorly characterised (3), the relative contributions of these factors remain speculative. The absence of aflatoxin biomarkers and metabolic profiling in this study is therefore not merely a methodological limitation but a fundamental barrier to understanding the true aetiological architecture of HCC in this population.

The median age of 42 years is relatively young and mirrors the pattern across sub-Saharan Africa, where HCC occurs one to two decades earlier than in high-income countries (6). This has profound implications for workforce productivity and economic development. The age difference across viral-status group with HBV-only cases presenting at a median of 39 years vs 48 years in neither group; supports the hypothesis that HBV-related HCC occurs earlier, likely due to perinatal or early childhood acquisition of infection with subsequent decades of chronic inflammation (6,15). The male predominance (71%) is consistent with global patterns and likely reflects both biological factors (androgen-mediated hepatocarcinogenesis) and behavioural differences in exposure to risk factors such as alcohol (16,17). However, the differential distribution of alcohol use across viral-status groups reported by only 18% of HBV-only cases versus 44% of both the co-infected and neither group, suggests that behavioural factors also play a significant role. This finding challenges the assumption that HBV is the sole driver in all cases. The higher alcohol prevalence in the ‘neither’ group raises the possibility that alcohol-related hepatocarcinogenesis maybe under-recognised in Tanzania, particularly given the cultural acceptability of alcohol consumption and the absence of systematic screening for alcohol use disorders in primary care (18,19).

Perhaps the most concerning finding is the low proportion of patients with documented cirrhosis (24%). This contrasts sharply with Western cohorts where 80-90% of HCC arises in cirrhotic livers (14). Several explanations are possible including the underdiagnosis due to lack of transient histopathology, the difference in HBV-related hepatocarcinogenesis where viral integration and direct oncogenic effects may drive malignancy without established cirrhosis, or documentation gaps in retrospective records (7). This finding warrants prospective validation with systematic fibrosis assessment (14,15,20).

The annual case distribution, which peaked in 2021 and subsequently declined which must be interpreted with caution. While the easier option would be to attribute this pattern to absolute epidemiological trends, however, the more self-explanatory reason would be disruption to healthcare access during the COVID-19 pandemic (21). The 2021 peak likely a combination of delayed presentations from 202 and increased healthcare engagement following the initial pandemic shock. The subsequent decline may reflect reduced diagnostic capacity, patient hesitancy or both. This interpretation is supported by the observation that the decline was consistent across all viral-status groups, suggesting a systemic rather than aetiology-specific effect. The implication is that cancer surveillance systems in Tanzania remain fragile and highly susceptible to external shocks, a finding that has direct relevance for pandemic preparedness planning (22,23).

The integration of HCC surveillance into existing HIV and hepatitis programs represents a pragmatic implementation strategy that require evaluation. Tanzania’s HIV infrastructure in well-established, with decentralised testing and treatment services reaching millions of people. Leveraging this platform for HBV screening and HCC surveillance could accelerate progress toward WHO elimination targets while addressing the growing HCC burden. However, such integration must be accompanied by rigorous process evaluation to identify contextual barriers and facilitators, and by cost-effectiveness analysis to inform resource allocation decisions in a severely constrained health system.

This study has several limitations (i) Its retrospective, single-centre design at a national referral hospital may not represent the wider HCC burden in Tanzania, particularly among rural patients who never reach tertiary care. (ii)Reliance on routine records led to missing or inconsistently documented data, so only 197 participants with adequate records were enrolled, limiting statistical power and precision. (iii) Aflatoxin biomarkers, metabolic profiling and systematic fibrosis assessment were not collected, leaving non-B non-C aetiology and cirrhosis status uncertain. Findings are therefore exploratory and require prospective multicentre validation with standardised data collection.

## Conclusion

This study shows that HBV remains the dominant viral aetiology of HCC at Muhimbili National Hospital, accounting for 60.4% of cases as monoinfection, and 65.0% including HCV co-infection. HCC presented at a young age (median 42 years), particularly in HBV-related disease, and over one-third of patients were negative for both HBV and HCV, with alcohol use more common in this group. These findings support strengthening HBV vaccination, screening, and antiviral treatment, integrating HCC surveillance into existing HIV and hepatitis services, and conducting prospective studies with systematic aetiological and fibrosis assessment.

## Data Availability

The dataset analyzed in this study is available from the corresponding author upon reasonable request and with permission from Muhimbili National Hospital.

## Acknowledgements

The authors express their sincere gratitude to the staff members of the Central Pathology Laboratory and the Gastroenterology department at Muhimbili National Hospital for their assistance with record retrieval and technical support.

## Reference

1. Chidambaranathan-Reghupaty S, Fisher PB, Sarkar D. Hepatocellular carcinoma (HCC): Epidemiology, etiology and molecular classification. Adv Cancer Res. 2021;149:1–61. doi: 10.1016/bs.acr.2020.10.001. Epub 2020 Nov 28.

2. Kinyenje E, Kishimba R, Mohamed M, Mwafulango A, Eliakimu E, Kwesigabo G. Aflatoxicosis outbreak and its associated factors in Kiteto, Chemba and Kondoa Districts, Tanzania. PLOS Glob Public Health. 2023 Aug 8;3(8):e0002191. doi:10.1371/journal.pgph.0002191 PubMed PMID: 37552664; PubMed Central PMCID: PMC10409262.

3. Nevola R, Tortorella G, Rosato V, Rinaldi L, Imbriani S, Perillo P, et al. Gender Differences in the Pathogenesis and Risk Factors of Hepatocellular Carcinoma. Biology. 2023 Jul 11;12(7):984. doi:10.3390/biology12070984 PubMed PMID: 37508414; PubMed Central PMCID: PMC10376683.

4. Shen C, Jiang X, Li M, Luo Y. Hepatitis Virus and Hepatocellular Carcinoma: Recent Advances. Cancers (Basel). 2023 Jan 15;15(2):533. doi: 10.3390/cancers15020533.

5. Yang JD, Mohamed EA, Aziz AOA, Shousha HI, Hashem MB, Nabeel MM, et al. Characteristics, management, and outcomes of patients with hepatocellular carcinoma in Africa: a multicountry observational study from the Africa Liver Cancer Consortium. Lancet Gastroenterol Hepatol. 2017 Feb;2(2):103–11. doi:10.1016/S2468-1253(16)30161-3 PubMed PMID: 28403980.

6. Sobnach S, Kotze U, Spearman CW, Sonderup M, Nashidengo PR, Ede C, et al. The management and outcomes of hepatocellular carcinoma in sub-Saharan Africa: a systematic review. HPB. 2024 Jan 1;26(1):21–33. doi:10.1016/j.hpb.2023.09.015 PubMed PMID: 37805364.

7. Nguyen VT, Law MG, Dore GJ. Hepatitis B-related hepatocellular carcinoma: epidemiological characteristics and disease burden. J Viral Hepat. 2009 Jul;16(7):453–63.

8. Abdelhamed W, El-Kassas M. Hepatitis B virus as a risk factor for hepatocellular carcinoma: There is still much work to do. Liver Res. 2024 Jun 1;8(2):83–90.

9. Manrai M, Jha AA, Pachisia AV, Dawra S. Chronic hepatitis B: Is it time for expanded antiviral treatment? World J Virol. 2025 Sep 25;14(3):103347

10. Kilonzo SB, Nkandala I, Rudovick L, Jaka HM, Mirambo MM, Mshana SE, Kajogoo VD, Shao ER. Prevalence of Hepatitis B Virus Infection in Tanzania: A Systematic Review and Meta-Analysis. J Trop Med. 2024 Jun 5;2024:4178240.

11. Ministry of Health, Community Development, Gender, Elderly and Children (MoHCDGEC). National strategic plan for the control of viral hepatitis 2018/19-2022/23. Dodoma: MoHCDGEC; 2018. Available from: https://www.globalhep.org/data-profiles/countries/tanzania

12. Jaka H, Mshana SE, Rambau PF, Masalu N, Chalya PL, Kalluvya SE. Hepatocellular carcinoma: clinicopathological profile and challenges of management in a resource-limited setting. World J Surg Oncol. 2014 Aug 2;12:246.

13. Mwanga A, Mbuguje E, Alswang J, Brand N, Swallow A, Mwanakulya DB, et al. Report from the first Tanzania Liver Cancer Conference: a call for action to unite in the fight against liver cancer in Sub-Saharan Africa, 17–18 March 2023, Dar es Salaam, Tanzania. ecancermedicalscience. 2023 May 2;17:1543. doi:10.3332/ecancer.2023.1543 PubMed PMID: 37377677; PubMed Central PMCID: PMC10292849.

14. Amin N, Anwar J, Sulaiman A, Naumova NN, Anwar N. Hepatocellular Carcinoma: A Comprehensive Review. Diseases. 2025 Jul 2;13(7):207.

15. Boora S, Sharma V, Kaushik S, Bhupatiraju AV, Singh S, Kaushik S. Hepatitis B virus-induced hepatocellular carcinoma: a persistent global problem. Braz J Microbiol Publ Braz Soc Microbiol. 2023 Jun;54(2):679–89.

16. Nevola R, Tortorella G, Rosato V, Rinaldi L, Imbriani S, Perillo P, et al. Gender Differences in the Pathogenesis and Risk Factors of Hepatocellular Carcinoma. Biology. 2023 Jul 11;12(7):984.

17. Takahashi K, Ikegami T, Kato A, Yamada N, Iwanaga T, Sakuma T, et al. The Male Predominance in HBV-Related Hepatocellular Carcinoma: Unraveling the Axis of Androgen Receptor, Viral Replication, and Immune Evasion via NKG2D Ligands. Onco. 2026 Mar;6(1):15.

18. Mushi D, Moshiro C, Hanlon C, Francis JM, Teferra S. Missed opportunity for alcohol use disorder screening and management in primary health care facilities in northern rural Tanzania: a cross-sectional survey. Subst Abuse Treat Prev Policy. 2022 Jul 6;17:50.

19. Misso K, Takang CM, Mosha E, Alloyce JP, Gwanika Y, Kalonge S, et al. Clinico-demographic profile and Outcome of Hepatocellular Carcinoma Patients in Northern Tanzania – A 7-year Retrospective Review. Med Res Arch. 2026 Jan 27;14(1).

20. Kew MC. Epidemiology of chronic hepatitis B virus infection, hepatocellular carcinoma, and hepatitis B virus-induced hepatocellular carcinoma. Pathol Biol (Paris). 2010 Aug;58(4):273–7.

21. Mwanja EL, Mshenga MM, Alexander AP, Makuchilo MS, Kagya KM, Otladisa KS. Understanding the impact of the COVID-19 pandemic on HIV/AIDS care and management in Tanzania: challenges, adaptations and lessons learnt—a review. BMJ Public Health. 2024 Sep 18;2(2).

22. Rick TJ, Aagard M, Erwin E, Leintz C, Danik E, Serventi F, et al. Barriers to Cancer Care in Northern Tanzania: Patient and Health-System Predictors for Delayed Presentation. JCO Glob Oncol. 2021 Oct 19;7:GO.21.00253.

23. Ogunmuyiwa J, Witty CE, Wuraola F, Aderounmu A, Adisa A, Olasehinde O, et al. Strategies for overcoming cancer research challenges for early-career investigators in sub-Saharan Africa: a narrative review. Lancet Reg Health - Afr. 2026 Sep 12;100149.

